# Brain age in children and adolescents: Test-retest reliability across algorithms and MRI acquisition protocols

**DOI:** 10.64898/2026.12.02.26369423

**Authors:** Kristen A O’Connor, Jamie L Hanson

## Abstract

Brain age is a machine learning-based measure that attempts to quantify biological development and aging by predicting age from structural neuroimaging data. The difference between brain age and chronological age, a biomarker known as the brain age gap (BAG), is thought to indicate accelerated development or aging when positive and delayed when negative. The BAG has been linked to clinical outcomes and environmental factors, but its psychometric properties remain understudied in youth, and its test-retest reliability has not yet been examined. We evaluated the test-retest reliability of brain age and the BAG across six algorithms (Kaufmann, Pyment, Centile, Drobinin, Whitmore, AgeDiffuse; with bias-corrected versions where available) in a clinically diverse sample of 127 youth aged 5 to 22 years from the Healthy Brain Network. Participants completed two runs each of two T1-weighted MRI protocols within a single session, one optimized for spatial resolution (HCP) and one using volumetric navigators to correct for head motion (vNavNorm). As predicted, reliability was generally good for predicted brain age but fell to the moderate range for the BAG for most algorithms (pooled intraclass correlation coefficients [ICCs] 0.56 to 0.71), suggesting that roughly 30% to 45% of BAG variance reflected measurement error. ICCs were higher for vNavNorm than for HCP for every algorithm, for both brain age and the BAG. Between-run Bland-Altman limits of agreement ranged from about ±0.3 to ±5 years for most algorithms, meaning that a child’s BAG could differ by up to several years between scans from the same session and protocol. Agreement among algorithms was moderate for brain age (median *r* = 0.67) and weak for the BAG (median *r* = 0.39). All algorithms showed proportional bias, with the BAG decreasing as chronological age increased, even in bias-corrected versions. These results suggest that further work is needed to improve the reliability of the BAG and support its use as a stand-alone measure of brain development in youth.

## 1. INTRODUCTION

Over the past several decades, a range of biomarkers has emerged to quantify biological aging (e.g., telomere length, epigenetic clocks). One of the most recent measures is that of “brain age”: an estimate that uses machine learning to predict an individual’s age based on neuroimaging data. The difference between predicted age and chronological age, known as the “brain age gap” (BAG), is thought to indicate accelerated development or aging when positive and delayed when negative (Michael et al., 2026). In adults, larger BAGs have been associated with a range of clinical outcomes, including cognitive impairment and dementia (Bacas et al., 2023; Gaser et al., 2013; Legaz et al., 2026), psychiatric disorders (Schulz et al., 2025), mortality risk (Cole et al., 2018), as well as adverse social and environmental conditions such as chronic stress and low social support (Schulz et al., 2025).

More recently, brain age has been extended to pediatric populations, where the BAG has been associated with cognitive ability (Ray et al., 2023), pubertal maturation (Whitmore et al., 2023), socioeconomic disadvantage (Rakesh et al., 2021), and early-life adversity (Beck et al., 2025). Yet brain age estimates in youth remain understudied. For example, in youth samples, associations between brain age and outcomes have been inconsistent and sometimes opposite in direction (Michael et al., 2026). Further, while accuracy has been compared across algorithms in youth (Michael et al., 2026), reliability has been examined almost entirely in adult samples (Dular & Špiclin, 2024).

The lack of data on algorithms’ test-retest reliability (i.e., the degree to which they produce consistent estimates across repeated scans) is a significant limitation for interpreting brain age estimates in youth. Brain age estimates are sensitive to the population on which the algorithm was trained (Adkins & Hanson, 2025; Jirsaraie et al., 2023), a concern when models trained on adults are applied to children and adolescents. In addition, the narrower age ranges typical of pediatric samples can distort standard accuracy metrics, shrinking correlations while making errors appear deceptively small (de Lange et al., 2022). Regression to the mean can also cause algorithms to overestimate age in younger individuals and underestimate it in older ones (Butler et al., 2021; de Lange et al., 2022).

Recent work has begun to benchmark brain age algorithms directly in youth but remains incomplete. Comparing five algorithms across two population-based cohorts, Michael et al. (2026) found that performance depended on the algorithm, its training age range, and the age range of the sample. Algorithms correlated with one another inconsistently, from weak to strong depending on the pair, and varied in their sensitivity to acquisition sequence, image quality, and pubertal stage. The two least accurate algorithms, Whitmore and Kaufmann, had training ranges that overlapped poorly with the primary cohort, the former trained only on young adolescents and the latter predominantly on adults. Accuracy also depended on the age range of the cohort itself. In the second cohort, which had a much narrower age range, all algorithms performed worse, which was not explained by sociodemographic differences. However, because each participant in both cohorts was scanned only once, test-retest reliability could not be assessed, leaving unclear whether variation in brain age estimates reflects genuine differences in brain development or measurement error.

The current study evaluated the test-retest reliability of brain age and the BAG across six commonly used algorithms in a pediatric sample from the Healthy Brain Network (HBN) (Alexander et al., 2017). These included algorithms trained across the lifespan (Kaufmann, Pyment, Centile) and algorithms trained specifically in youth (Drobinin, Whitmore, AgeDiffuse). HBN includes repeated structural MRI scans collected within a single session under two structural T1-weighted protocols, one favoring spatial resolution (HCP) and one using volumetric navigators to reduce head motion (vNavNorm), allowing us to also compare reliability across acquisition protocols. We assessed reliability using intraclass correlation coefficients (ICCs) and Bland-Altman analyses. We made three predictions. First, the BAG would show lower test-retest reliability than predicted brain age, as difference scores are typically less reliable than their components. Second, algorithms would agree only weakly to moderately with one another, consistent with prior cross-algorithm comparisons (Michael et al., 2026). Third, the motion-corrected protocol (vNavNorm) would show higher reliability than the higher-resolution protocol (HCP), given the sensitivity of brain age estimates to head motion (Hanson et al., 2024). In providing the first direct pediatric estimates of reliability across these algorithms, this work helps to characterize the psychometric properties of brain age in pediatric populations.

## 2. METHODS

### 2.1 Participants

Participants for the present study were drawn from the Healthy Brain Network (HBN), an initiative by the Child Mind Institute focused on child and adolescent mental health (Alexander et al., 2017). HBN uses a community-referred recruitment model to target children and adolescents aged 5-21 years at enrollment whose parents are concerned about their child’s psychiatric symptoms. Because recruitment is based on parental clinical concern rather than diagnosis or clinic referral, the resulting sample is clinically and developmentally diverse, although not epidemiologically representative. The HBN dataset includes repeated structural MRI scans that are rarely available in other pediatric cohorts, making it possible to evaluate the test-retest reliability of brain age estimates in youth.

From the full HBN dataset, we included 127 participants with repeated structural MRI scans. The final sample was 67.7% male, with a mean age of 11.3 years (*SD* = 3.6, range 5.4 to 22.0), and was racially and ethnically diverse, with 48% of participants identifying as non-White (see Table 1). Each participant completed two structural MRI sequences (HCP and vNavNorm), each acquired twice (run-01 and run-02) within a single session, for up to four scans per participant. Repeat runs were available for both sequences in nearly all participants (HCP, *n* = 126; vNavNorm, *n* = 127), yielding 507 unique scans for test-retest analysis. Some scans did not yield usable estimates for all algorithms. After these exclusions, 505 scans remained for AgeDiffuse (2 missing), 493 for each FreeSurfer-based algorithm (Drobinin, Kaufmann, Whitmore, and Centile; 14 missing), and 489 for Pyment (18 missing). Analyses used all available data for each algorithm, and cross-algorithm correlations were restricted to the 483 scans with complete data across all algorithms.

**Table 1.** Sample Characteristics.

| Characteristic | Overall (*N* = 127) |
|---|---|
| **Age (years)** |  |
| *M* (*SD*) | 11.3 (3.6) |
| Median [min, max] | 11.0 [5.4, 22.0] |
| **Sex** |  |
| Male | 86 (67.7) |
| Female | 41 (32.3) |
| **Race** |  |
| White | 63 (49.6) |
| Black or African American | 23 (18.1) |
| Hispanic | 13 (10.2) |
| Asian | 3 (2.4) |
| Two or more races | 22 (17.3) |
| Missing | 3 (2.4) |
| **Ethnicity** |  |
| Not Hispanic or Latino | 89 (70.1) |
| Hispanic or Latino | 27 (21.3) |
| Decline to specify | 7 (5.5) |
| Unknown | 3 (2.4) |
| Missing | 1 (0.8) |

*Note.* Values are *n* (%) unless otherwise indicated. Race and ethnicity follow the Healthy Brain Network response options, which include "Hispanic" under both.

The HBN protocol was approved by the Chesapeake Institutional Review Board. Written informed consent was obtained from participants aged 18 and older; for participants under 18, written consent was obtained from a legal guardian and assent from the participant (Alexander et al., 2017). The Institutional Review Boards of the University of Pittsburgh and the Medical College of Wisconsin determined that this secondary analysis of de-identified data did not constitute human subjects research.

### 2.2 Neuroimaging Data Acquisition and Quality Assessment

The dataset includes T1-weighted MRI scans acquired using a Siemens Magnetom Prisma 3T scanner (Siemens Healthcare GmbH, Erlangen, Germany) at the CitiGroup Cornell Brain Imaging Center. Two 3D magnetization-prepared rapid gradient echo (MPRAGE) sequences were acquired for each participant. The first was adapted from the Human Connectome Project (HCP), with isotropic 0.8 mm spatial resolution (repetition time (TR) = 2500 ms, echo time (TE) = 3.15 ms, inversion time (TI) = 1060 ms, flip angle (FA) = 8°, 224 slices). The second incorporated volumetric navigators (vNavs) for prospective motion correction and surface-coil intensity normalization (vNavNorm), with isotropic 1.0 mm spatial resolution (TR = 2500 ms, TE = 2.88 ms, TI = 1060 ms, FA = 8°, 176 slices). Each sequence was acquired twice within the same session (run-01 and run-02) to permit test-retest analysis with structural MRI scans acquired in the same session.

To determine scan inclusion or exclusion, we assessed image quality using a CAT12 image quality rating (Computational Anatomy Toolbox) (Gaser et al., 2024), computed for each scan directly from the T1-weighted image. The rating aggregates four indices of scan quality (noise-to-contrast ratio, coefficient of joint variation, inhomogeneity-to-contrast ratio, and root mean square [RMS] voxel resolution) into a single score ranging from 0 to 1, where higher values reflect better image quality. We removed any poor-quality images with a CAT12 rating below 0.8, similar to past reports (Bacas et al., 2023; Gilmore et al., 2021).

Some scans failed FreeSurfer reconstruction or a voxel-based algorithm’s native preprocessing (described below) and were excluded. These exclusions are reflected in the per-algorithm scan counts.

### 2.3 Brain Age Algorithms

We used six algorithms to estimate brain age: Pyment, Kaufmann, Centile, Drobinin, Whitmore, and AgeDiffuse (Table S1). We selected algorithms that are widely used, publicly available, and collectively span youth and lifespan training samples. They differ in their inputs: the two voxel-based algorithms (Pyment, AgeDiffuse) operate on raw or minimally processed T1-weighted images, whereas the four region-based algorithms (Kaufmann, Centile, Drobinin, Whitmore) require features derived from FreeSurfer (version 7.4.1) (Fischl, 2012). Standard recon-all processing yielded skull-stripped, spatially normalized brains with subcortical segmentation and cortical surface reconstruction and parcellation, from which regional features were drawn using the Desikan-Killiany (Desikan et al., 2006) and aseg (Fischl et al., 2002) atlases. Several algorithms also produce a bias-corrected estimate that adjusts for the tendency to overestimate age in younger individuals and underestimate it in older ones. We retained both corrected and uncorrected values when available.

#### 2.3.1 Pyment (Leonardsen et al., 2022)

Pyment is a 3D convolutional neural network (Simple Fully Convolutional Network; SFCN) trained on 34,285 healthy participants aged 3 to 95 from 21 independent public datasets. It operates on minimally preprocessed T1-weighted images and produces a single uncorrected estimate. Preprocessing was limited to skull-stripping via FreeSurfer’s -autorecon1 command. Code: https://github.com/estenhl/pyment-public.

#### 2.3.2 Kaufmann (Kaufmann et al., 2019)

Kaufmann is a gradient tree boosting (XGBoost) model trained on 35,474 healthy participants aged 3 to 89 across 42 datasets, with separate models for males and females. It operates on 1,118 structural features (cortical thickness, surface area, and volume from the HCP-MMP1.0 parcellation (Glasser et al., 2016), plus cerebellar, subcortical, and cortical summary statistics) and produces a single uncorrected estimate. FreeSurfer output was converted from the Desikan-Killiany atlas to the HCP-MMP1.0 parcellation to extract these features. Code: https://github.com/tobias-kaufmann/brainage.

#### 2.3.3 Centile (Yu et al., 2024)

Centile is a support vector regression model (radial basis function kernel) (SVR-RBF) trained on 35,683 healthy individuals aged 5 to 90 from multiple international sites, with sex-specific models fit separately across two age ranges (5 to 40 and 40 to 90). It operates on 150 structural features (cortical thickness, surface area, and subcortical volumes from the Desikan-Killiany and aseg atlases) and produces uncorrected and bias-corrected estimates. FreeSurfer output was used directly. Code: https://github.com/CentileBrain/centilebrain.

#### 2.3.4 Drobinin (Drobinin et al., 2022)

Drobinin is a gradient tree boosting (XGBoost) model trained on 1,299 typically developing adolescents aged 9 to 19 from 6 cohorts. It operates on 189 structural features (regional gray-matter volume and surface area plus global and subcortical volumes, excluding cortical thickness) and produces uncorrected and bias-corrected estimates. FreeSurfer output was used directly. Code: https://github.com/GitDro/DevelopmentalBrainAge.

#### 2.3.5 Whitmore (Whitmore et al., 2023)

Whitmore is a gradient tree boosting (XGBoost) model trained on the Adolescent Brain Cognitive Development (ABCD) Study using two age-specific submodels: a baseline model (*N* = 4,559, ages 9 to 11) and a follow-up model (*N* = 2,989, ages 10 to 13). It operates on 175 structural features (the Drobinin feature set reduced to those available in ABCD) and produces uncorrected and bias-corrected estimates. We used the baseline model’s uncorrected and bias-corrected estimates. FreeSurfer output was used directly. Code: https://github.com/LucyWhitmore/BrainAGE-Maturation.

#### 2.3.6 AgeDiffuse (Zapaishchykova et al., 2024)

AgeDiffuse is a regression diffusion deep-learning model (a dual-guidance diffusion network) trained on 4,549 healthy children and adolescents aged 3 to 30 from 8 datasets. It operates on raw T1-weighted images as 2D axial slices and produces a single consensus estimate from a five-slice ensemble. Its native pipeline performs rigid registration to the NIH Pediatric Database (NIHPD) template, HD-BET skull-stripping, resampling to 1 mm, N4 bias correction, and intensity normalization before slice extraction. Code: https://github.com/AIM-KannLab/pediatric-brain-age.

### 2.4 Statistical Analyses

All analyses were conducted in R version 4.6.1 (2026-06-24). For each algorithm, the BAG was calculated as the difference between predicted brain age and chronological age. For algorithms producing both uncorrected and bias-corrected estimates, BAGs were computed separately for each. We assessed the test-retest reliability of predicted brain age and the BAG using intraclass correlation coefficients (ICCs), agreement and age-related bias using Bland-Altman analyses, and agreement among algorithms using Pearson correlations.

ICCs measure how closely brain age estimates agree across repeated scans, typically ranging from 0 (no agreement) to 1 (perfect agreement). Whereas ICCs show how well estimates agree overall, Bland-Altman analyses show how large the disagreement is, in years. They report the average difference between scans (bias), with values near zero indicating no consistent difference, as well as the range within which 95% of differences fall (the limits of agreement, or LoA). We additionally used Bland-Altman plots to compare predicted brain age with chronological age to show whether each algorithm systematically over– or underestimated age and whether this error varied with age (proportional bias). Lastly, Pearson correlations measure how strongly two algorithms’ estimates are related, from -1 (a perfect negative linear relationship) through 0 (no relationship) to +1 (a perfect positive linear relationship). A correlation near 1 means that two algorithms agree on how participants compare to one another (i.e., estimates from both algorithms for the same participant are both high or both low compared with other participants), but not that they produce the same values.

#### 2.4.1 Test-retest reliability

Test-retest reliability was assessed using ICC(2,1), a two-way random-effects model of absolute agreement for single measurements. ICCs were computed between the two runs (run-01 and run-02) within each sequence (HCP and vNavNorm) and pooled across sequences. Both predicted brain age and the BAG were assessed. Values were interpreted following Koo and Li (2016) and classified as poor (below 0.50), moderate (0.50 to 0.75), good (0.75 to 0.90), or excellent (above 0.90).

#### 2.4.2 Test-retest agreement and bias

Test-retest agreement and age-related bias were characterized using Bland-Altman analyses. For agreement, the difference between runs (run-02 minus run-01) was plotted against their mean, and the bias (mean difference) and 95% limits of agreement were computed. To assess age-related bias, each BAG was plotted against chronological age as an error-free reference (Krouwer, 2008). For each algorithm, we computed the mean BAG (constant offset) and fitted a linear regression of the BAG on chronological age, using the slope to quantify proportional bias (i.e., systematic variation in the BAG across age).

#### 2.4.3 Agreement among algorithms

We examined agreement among the algorithms using Pearson correlations (listwise deletion, *n* = 483), computed among the predicted brain age values, the BAGs, and between each algorithm’s predicted brain age and chronological age. Because three algorithms (Centile, Drobinin, and Whitmore) yield both uncorrected and bias-corrected estimates, correlations between the two outputs of these algorithms reflect their shared derivation and were not interpreted as agreement between distinct algorithms.

## 3. RESULTS

### 3.1 Test-retest reliability

*Predicted brain age*. Test-retest reliability of predicted brain age (ICC[2,1]) is shown in Figure 1A. Reliability was higher in the vNavNorm sequence than in HCP for every algorithm. It was lowest for Kaufmann (ICC = 0.49, 95% CI [0.34, 0.61] in HCP) and highest for Centile and AgeDiffuse across sequences, with Centile reaching 0.91 [0.87, 0.93] in vNavNorm and the remaining algorithms ranging from 0.73 to 0.88. Bias correction did not change the ICC for Drobinin or Whitmore, and changed it only negligibly for Centile.

**Figure 1A.**
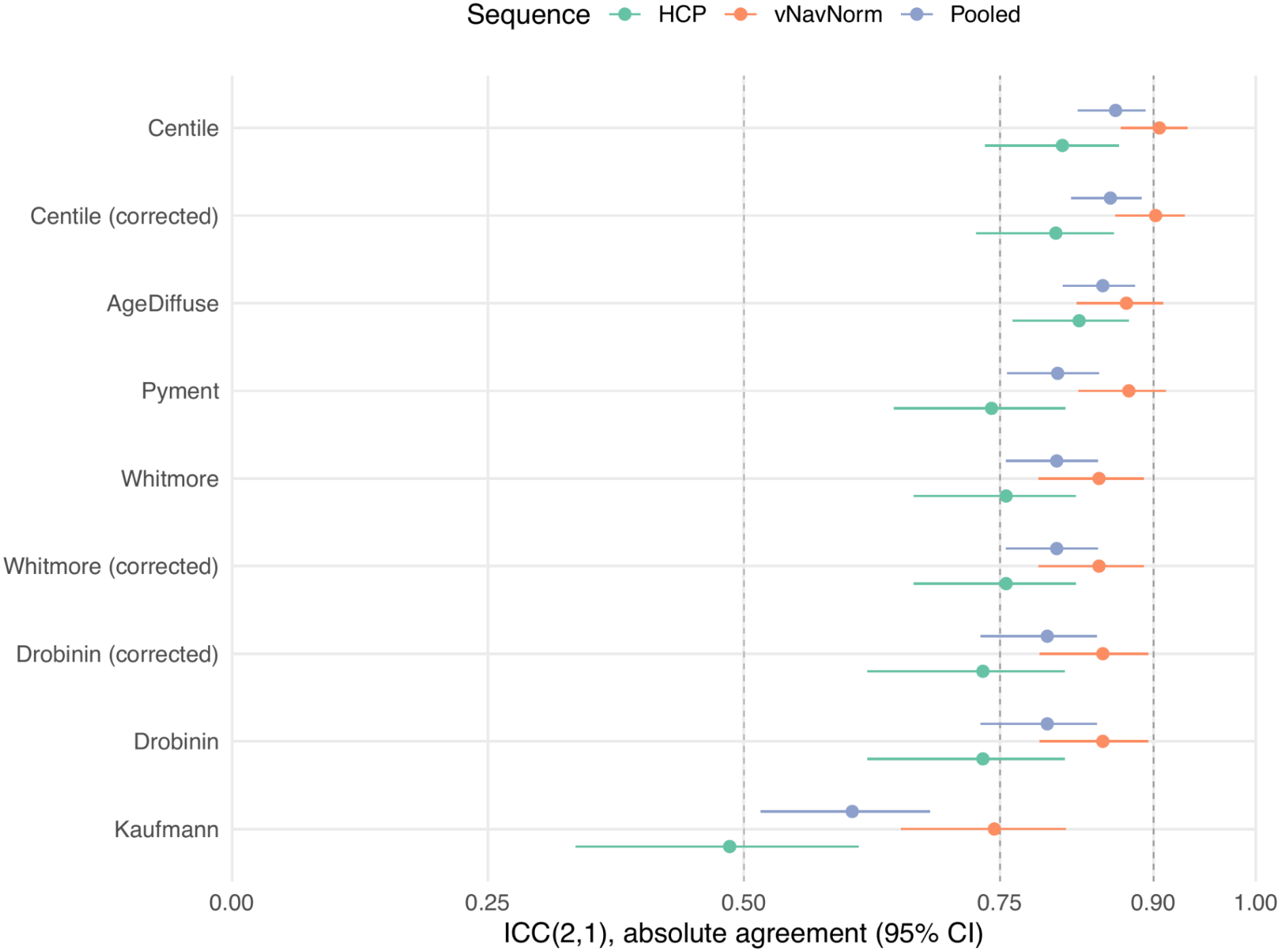
Test-Retest Reliability of Predicted Brain Age. *Note.* Intraclass correlation coefficients (ICC[2,1]; two-way random-effects, absolute agreement, single measurements) quantifying agreement between the two within-session runs (run-01 and run-02) for each algorithm’s predicted brain age, shown separately for the HCP and vNavNorm sequences and pooled across sequences. Points are point estimates and horizontal bars are 95% confidence intervals. Algorithms are ordered by mean ICC across the HCP, vNavNorm, and pooled estimates, from highest to lowest. Dashed vertical lines at 0.50, 0.75, and 0.90 mark the Koo and Li (2016) reliability categories (poor, moderate, good, excellent). Labels ending in “(corrected)” denote an algorithm’s bias-corrected output. Exact values are given in Table S2. HCP = Human Connectome Project sequence; vNavNorm = volumetric navigator sequence.

**Figure 1B.**
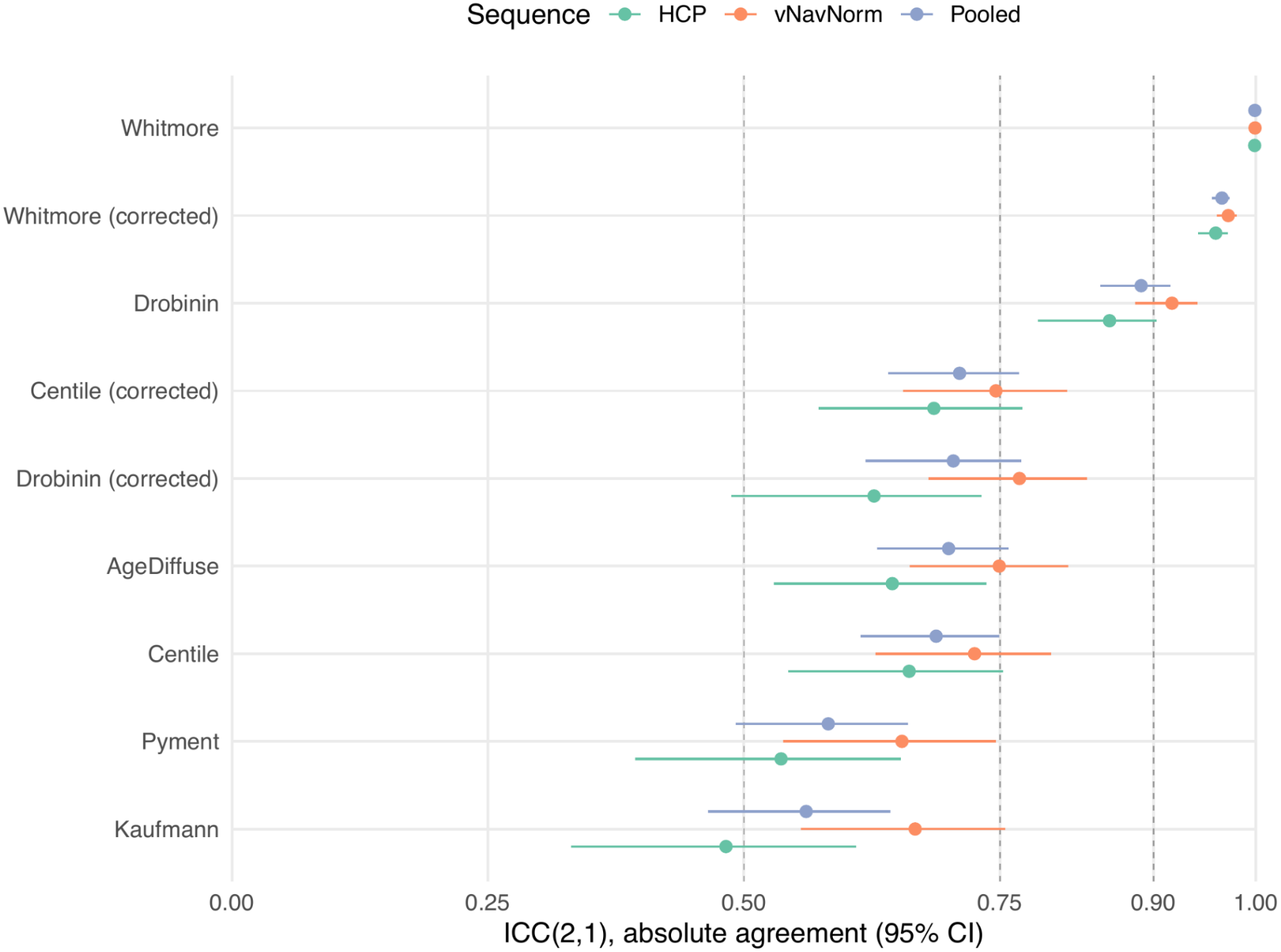
Test-Retest Reliability of the BAG. *Note.* Intraclass correlation coefficients (ICC[2,1]; two-way random-effects, absolute agreement, single measurements) quantifying agreement between the two within-session runs (run-01 and run-02) for each algorithm’s brain age gap (BAG; predicted brain age minus chronological age), shown separately for the HCP and vNavNorm sequences and pooled across sequences. Points are point estimates and horizontal bars are 95% confidence intervals. Algorithms are ordered by mean ICC across the HCP, vNavNorm, and pooled estimates, from highest to lowest. Dashed vertical lines at 0.50, 0.75, and 0.90 mark the Koo and Li (2016) reliability categories (poor, moderate, good, excellent). Labels ending in “(corrected)” denote an algorithm’s bias-corrected output. Exact values are given in Table S3. HCP = Human Connectome Project sequence; vNavNorm = volumetric navigator sequence.

*Brain age gap.* Reliability of the BAG (ICC[2,1]) is shown in Figure 1B. BAG reliability was lower than that of predicted brain age for most algorithms, the exceptions being Drobinin and both Whitmore versions. For Whitmore, and Drobinin to a lesser degree, BAG reliability was higher than predicted brain age reliability. However, because the ICC is the ratio of between-subject variance to total variance, this finding likely reflects greater between-subject variance in their BAG values rather than a reduction in measurement error (Dörfel et al., 2023). Bias correction had an inconsistent effect on BAG reliability. For Drobinin, the corrected BAG ICC was lower than the uncorrected (0.70 [0.62, 0.77] vs. 0.89 [0.85, 0.92]; non-overlapping confidence intervals). For Centile the two were comparable (0.71 [0.64, 0.77] vs. 0.69 [0.61, 0.75]), and for Whitmore both approached 1.00 (0.97 vs. 1.00). Kaufmann was again lowest (0.48 [0.33, 0.61] in HCP). The Whitmore BAG ICC exceeded 0.99 (Figure 1B); this likely reflects the very limited variation in its predicted ages.

### 3.2 Test-retest agreement and bias

*Test-retest agreement*. Bland-Altman analysis of the two within-session runs is shown for predicted brain age in Figure 2A and the BAG in Figure 2B. Between-run bias was near zero for most algorithms (largest for Kaufmann, about 1.4 years), so we focus on the width of the limits of agreement, which reflects a single scan’s measurement error. These ranged from about ±0.3 years (Whitmore) to nearly ±5 years (Pyment), and reached -12.4 to +15.2 years for Kaufmann.

**Figure 2A.**
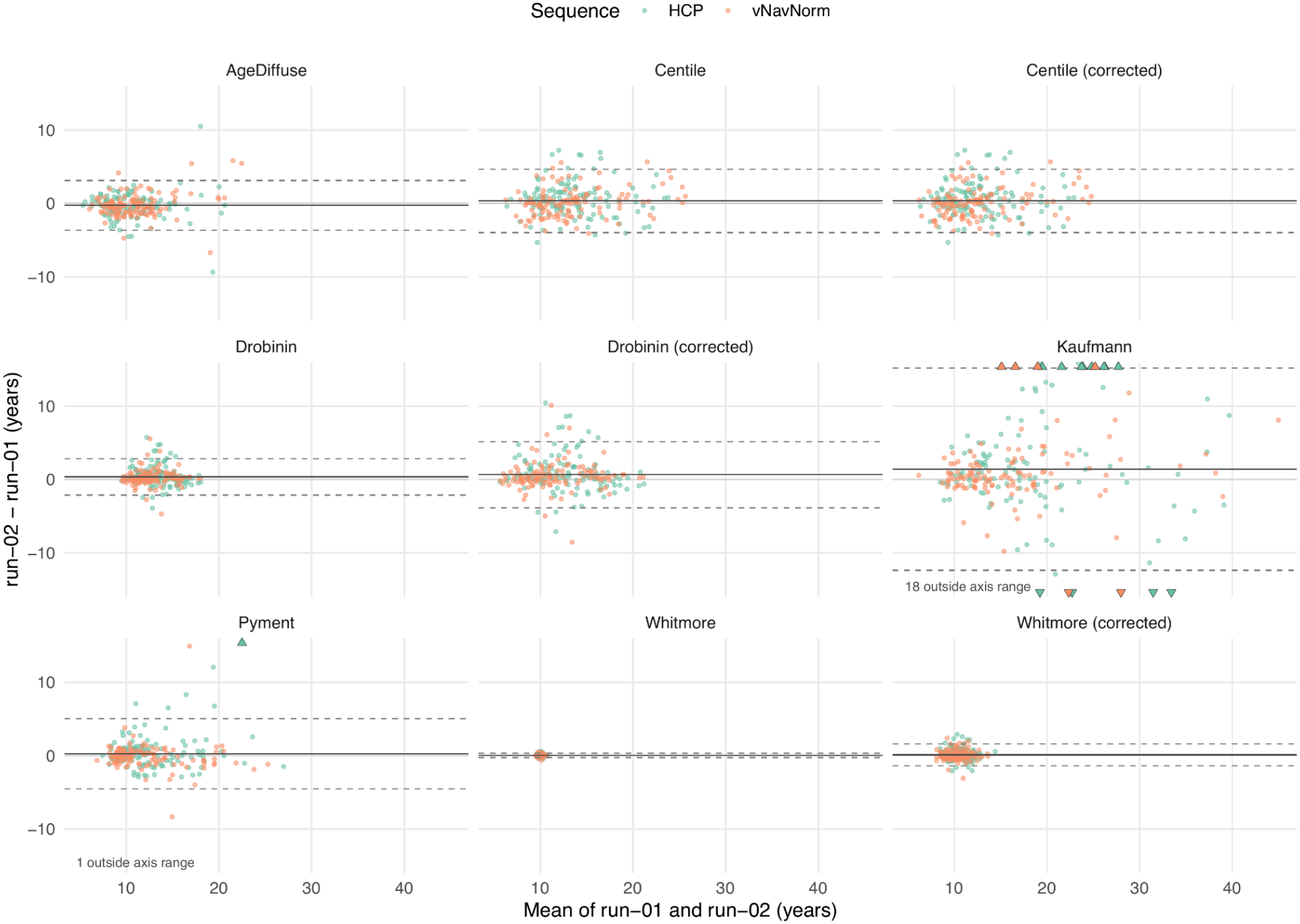
Test-Retest Agreement of Predicted Brain Age (Bland-Altman) *Note.* For each algorithm, the between-run difference in predicted brain age (run-02 minus run-01) is plotted against the mean of the two runs, with points colored by sequence (HCP, vNavNorm). The solid line is the bias (mean difference), and the dashed lines are the 95% limits of agreement, pooled across sequences. All panels share a y-axis of –16 to 16 years, and points outside the axis range are shown as triangles on the panel edge. Labels ending in “(corrected)” denote an algorithm’s bias-corrected output. Exact values are given in Table S4. HCP = Human Connectome Project sequence; vNavNorm = volumetric navigator sequence.

**Figure 2B.**
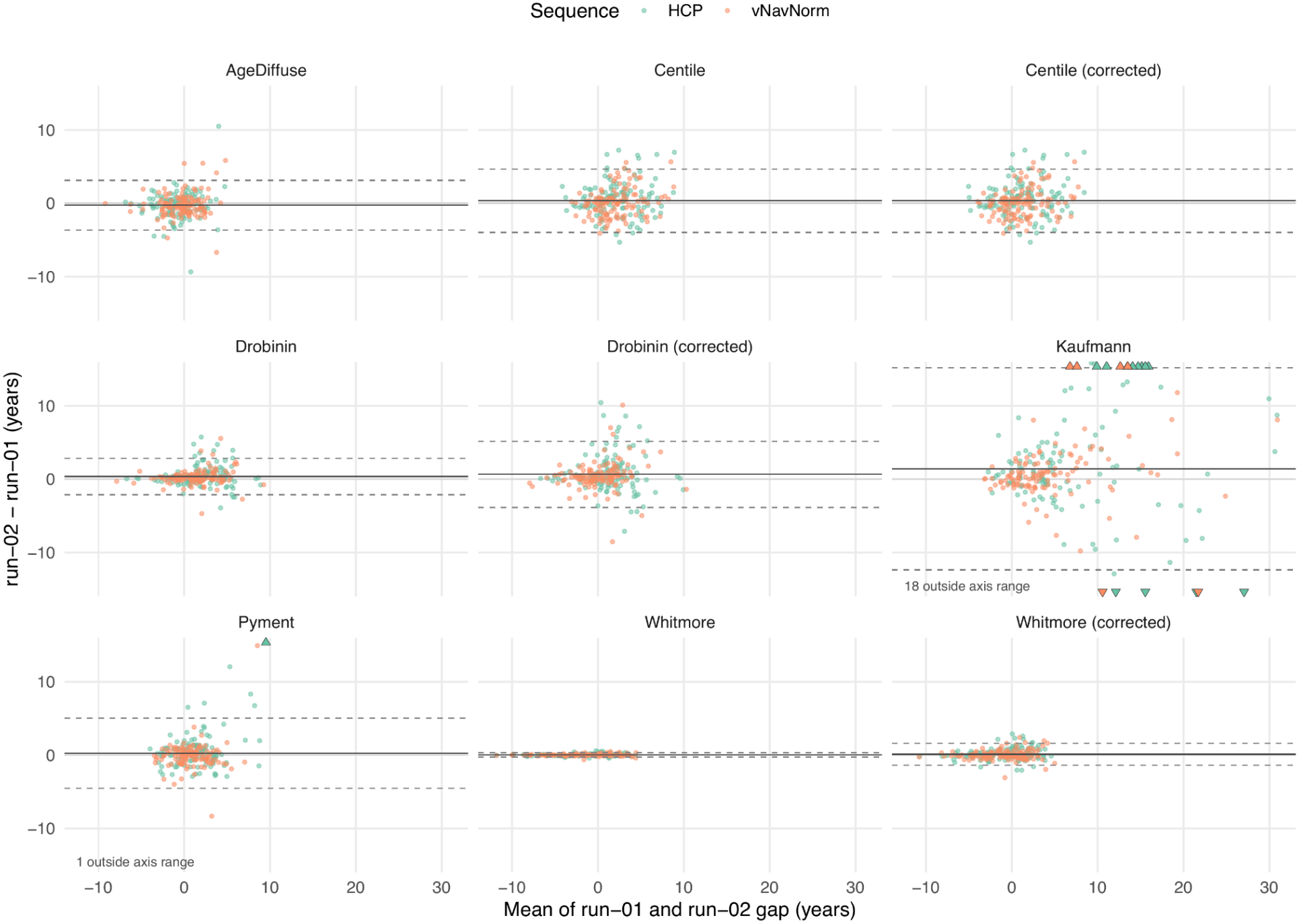
Test-Retest Agreement of the BAG (Bland-Altman) *Note.* For each algorithm, the between-run difference in the BAG (predicted brain age minus chronological age; run-02 minus run-01) is plotted against the mean of the two runs, with points colored by sequence (HCP, vNavNorm). The solid line is the bias, and the dashed lines are the 95% limits of agreement, pooled across sequences. All panels share a y-axis of –16 to 16 years, and points outside the axis range are shown as triangles on the panel edge. Because chronological age is constant across a participant’s two runs, BAG agreement is identical to that of predicted brain age. Labels ending in “(corrected)” denote an algorithm’s bias-corrected output. Exact values are given in Table S5. HCP = Human Connectome Project sequence; vNavNorm = volumetric navigator sequence.

**Figure 2C.**
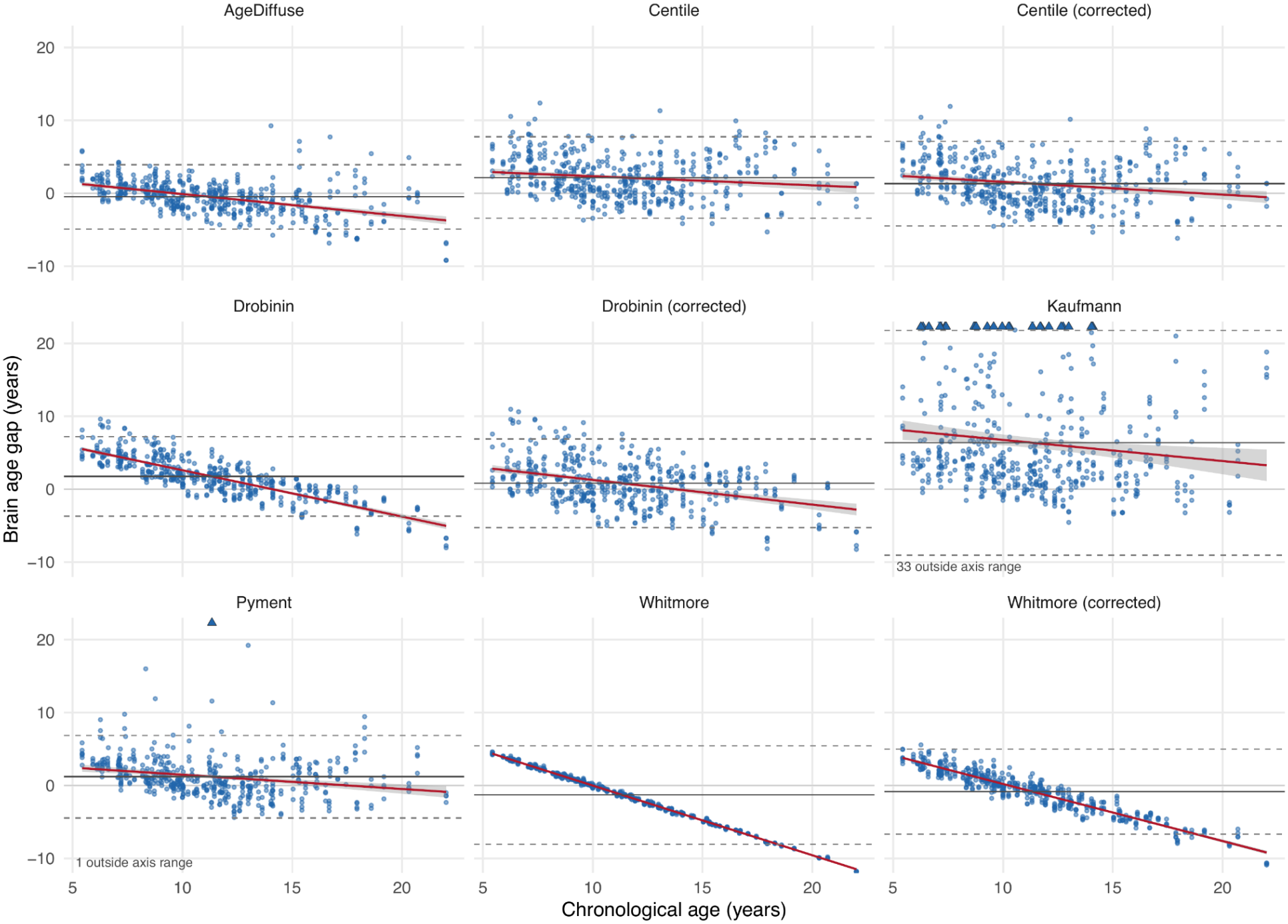
Agreement of the BAG With Chronological Age (Bland-Altman) *Note.* For each algorithm, the BAG (predicted brain age minus chronological age) is plotted against chronological age, treated as an error-free reference. The solid black line is the mean BAG (bias), and the dashed lines are the 95% limits of agreement. The red line and gray band show the fitted linear regression and its 95% confidence band. All panels share a y-axis of –12 to 23 years, and points outside the axis range are shown as triangles on the panel edge. Labels ending in “(corrected)” denote an algorithm’s bias-corrected output. Exact values are given in Table S6.

**Figure 2D.**
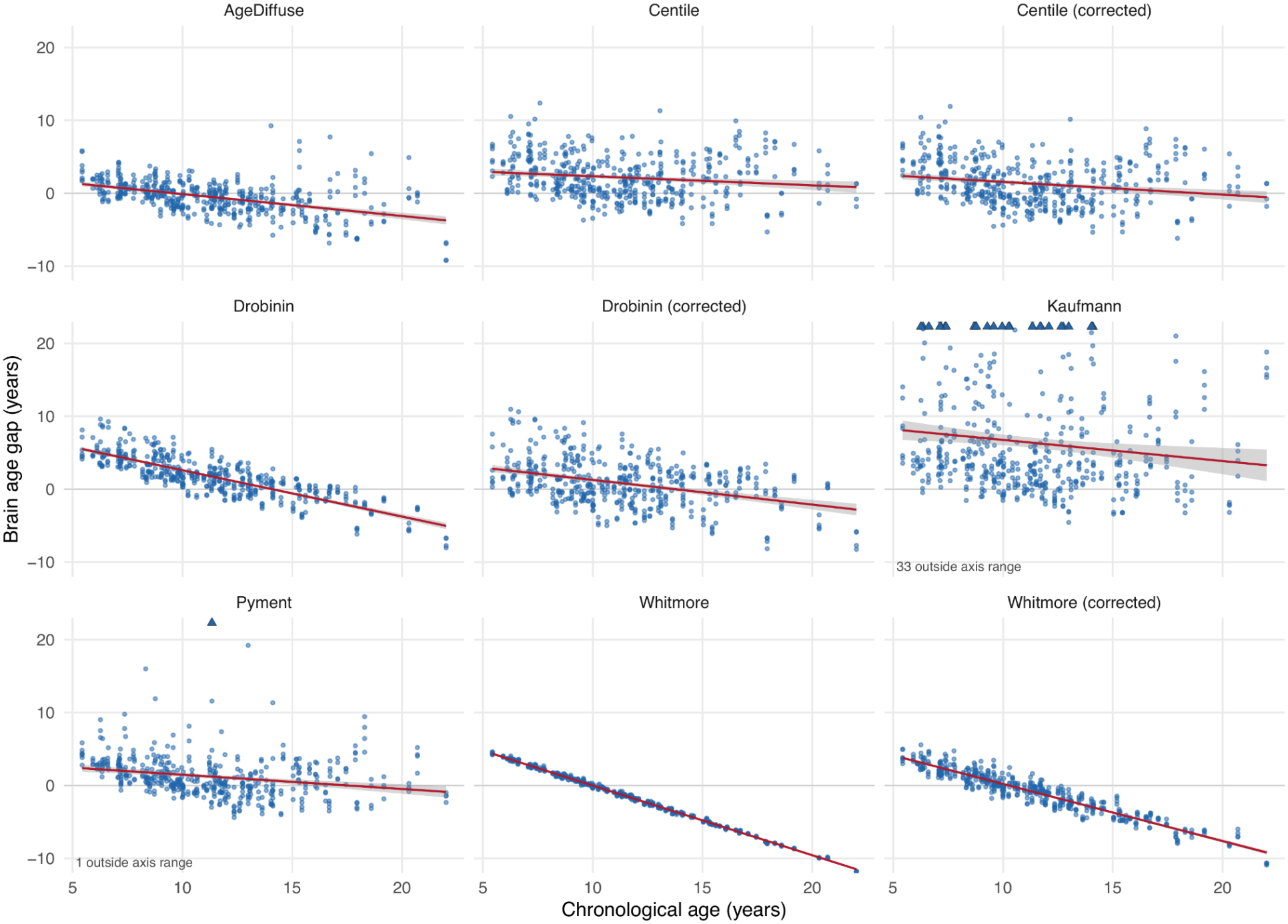
Age-Related (Proportional) Bias of the BAG. *Note.* For each algorithm, the BAG (predicted brain age minus chronological age) is plotted against chronological age, with a fitted linear regression (red line and 95% confidence band). The regression slope quantifies proportional bias (systematic variation in the BAG across age). All panels share a y-axis of –12 to 23 years, and points outside the axis range are shown as triangles on the panel edge. Labels ending in “(corrected)” denote an algorithm’s bias-corrected output. Exact values are given in Table S7.

Agreement for the BAG was identical to that for predicted brain age (Figure 2B), because agreement reflects the difference between a child’s two scans, which was unchanged. Limits of agreement were narrower for vNavNorm than for HCP for every algorithm (Tables S4 and S5).

*Bias relative to chronological age*. The BAG is plotted against chronological age in Figures 2C and 2D. Figure 2C adds the mean BAG and 95% limits of agreement, while Figure 2D shows the fitted regression of the BAG on chronological age. For most algorithms, the mean BAG was small. The exception was Kaufmann, which overestimated age by 6.4 years. For all algorithms, the BAG declined as chronological age increased, indicating proportional bias. This proportional-bias slope was shallowest for Centile (–0.12) and steepest for Whitmore (–0.96), Whitmore (corrected) (–0.78), and Drobinin (–0.64). Bias correction reduced the slope for Drobinin and Whitmore but not Centile (Figure 2D).

### 3.3 Agreement among algorithms

*Predicted brain age*. Pearson correlations among predicted brain ages and with chronological age, computed on complete cases (listwise deletion, *n* = 483), are shown in Figure 3A. Each algorithm’s predicted brain age correlated with chronological age from 0.35 (Kaufmann) to 0.79 (AgeDiffuse). Correlations among algorithms were moderate on average (*r* = 0.27 to 0.83, median 0.67).

**Figure 3A.**
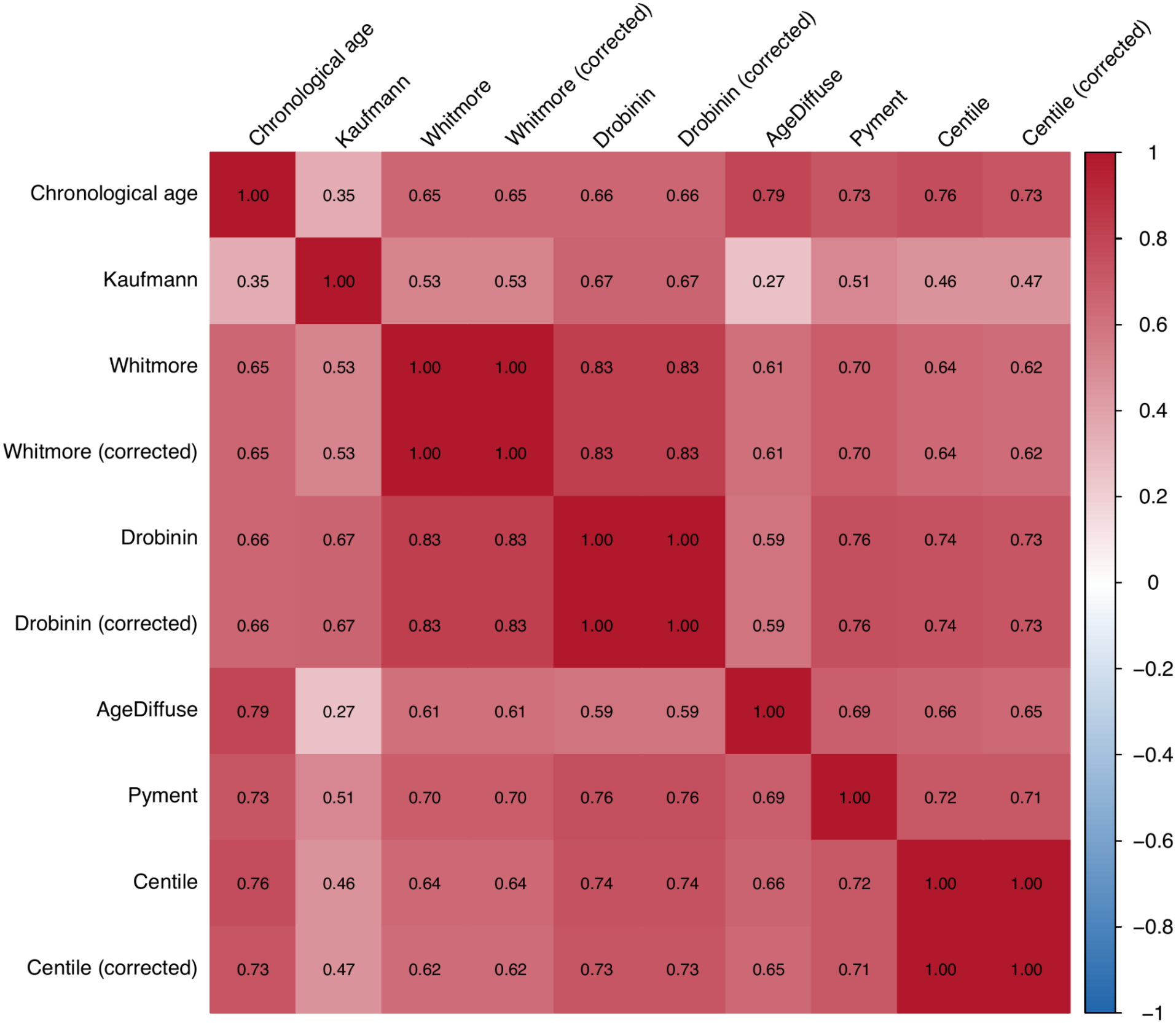
Agreement Among Predicted Brain Ages. *Note.* Pearson correlations among the algorithms’ predicted brain ages and chronological age (listwise deletion, *n* = 483 scans). Cells are shaded from blue (negative) through white (zero) to red (positive), with the coefficient printed in each cell. Variables are ordered by hierarchical clustering, with chronological age pinned at the left. Correlations between an algorithm’s uncorrected and bias-corrected outputs reflect their shared derivation and are not interpreted as agreement between distinct algorithms. Exact values are given in Table S8.

**Figure 3B.**
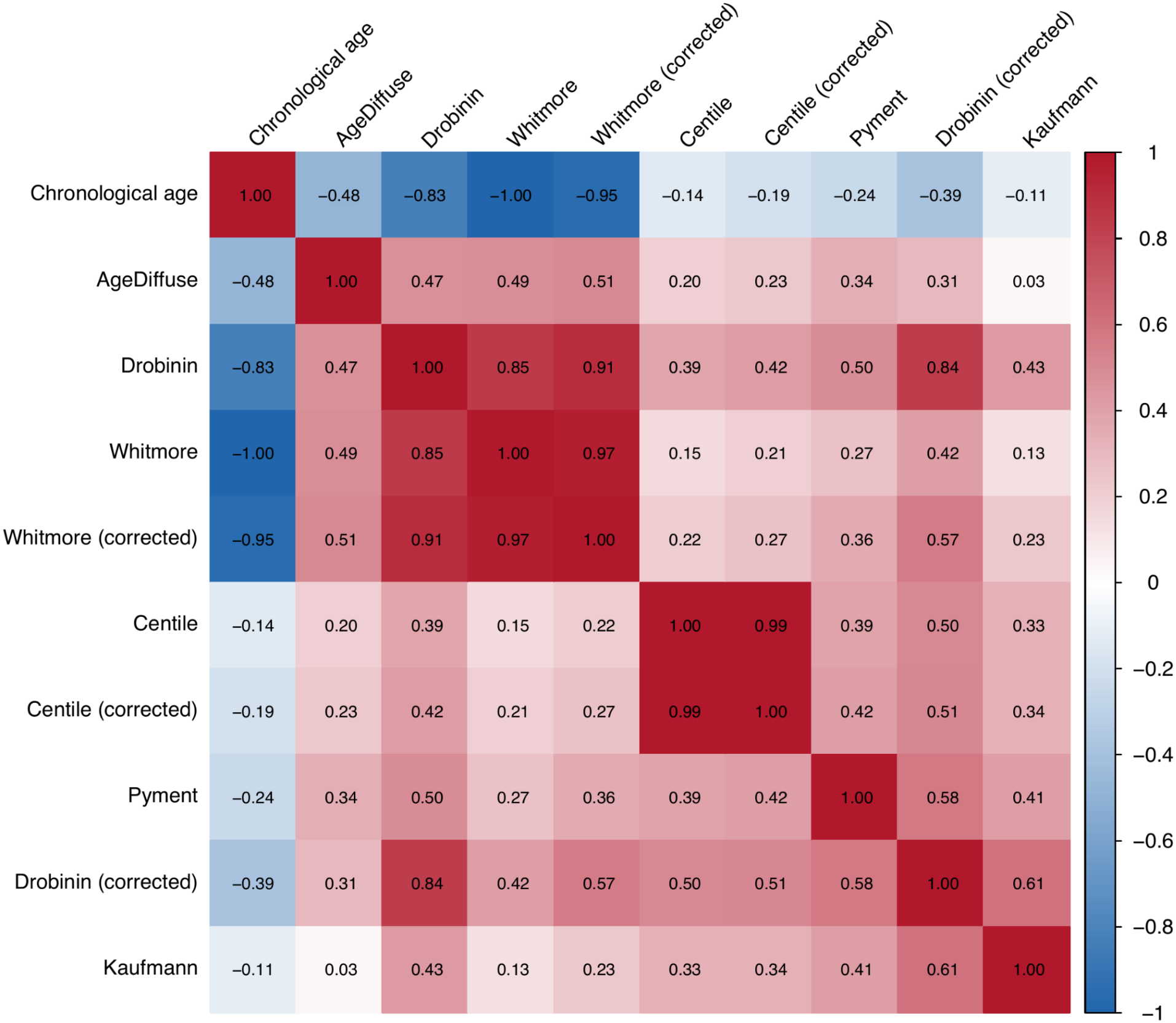
Agreement Among BAGs. *Note.* Pearson correlations among the algorithms’ BAGs (predicted brain age minus chronological age) and chronological age (listwise deletion, *n* = 483 scans). Cells are shaded from blue (negative) through white (zero) to red (positive), with the coefficient printed in each cell. Variables are ordered by hierarchical clustering, with chronological age pinned at the left. Correlations between an algorithm’s uncorrected and bias-corrected BAGs reflect their shared derivation and are not interpreted as agreement between distinct algorithms. Exact values are given in Table S9.

*Brain age gap*. Agreement among the BAGs was lower on average than among predicted brain ages (median falling from 0.67 to 0.39), though it ranged widely (*r* = 0.03 to 0.91; Figure 3B).

## 4. DISCUSSION

As predicted, test-retest reliability was generally good for predicted brain age but dropped to the moderate range for the BAG for most algorithms (Figures 1A and 1B). This indicates that a substantial portion of the BAG’s variance is due to measurement noise. Although algorithms showed minimal systematic bias, the limits of agreement varied substantially across algorithms, and almost all were large enough to raise concerns about the utility of the BAG as an individual-level measure in children. The limits of agreement ranged from about ±0.3 years (Whitmore) to nearly ±5 years (Pyment) and reached −12.4 to +15.2 years for Kaufmann (Figure 2A). Notably, errors of even ±2 to 3 years are substantial for pediatric research. Because brain development is rapid in childhood and adolescence, and the age range of pediatric samples is relatively narrow, measurement errors of this size could easily obscure individual differences in development. As expected, both reliability and agreement improved under the motion-corrected sequence (vNavNorm) compared to the higher-resolution sequence (HCP) for every algorithm, but improvements were generally modest and insufficient to resolve broader concerns about BAG reliability and agreement (Figures 1A and 1B; Tables S4 and S5).

Two additional findings are relevant to interpreting BAG findings in pediatric samples. First, consistent with prior work (Butler et al., 2021; de Lange et al., 2022), the BAG was biased with respect to age. Proportional bias is a well-known feature of the BAG across the lifespan, but it is especially consequential in pediatric samples because of their narrow age range. We found that every algorithm showed proportional bias, in which the BAG was higher in younger children and declined as chronological age increased (Figure 2D). Correction was not a clean solution for reducing age-related bias in our sample. For Drobinin, correction reduced bias but lowered reliability. Correction changed little for Whitmore, whose predicted ages were already nearly constant, and it did not reduce bias for Centile (Figures 2D and 1B). Second, as predicted, algorithms agreed only moderately on predicted brain age (median *r* = 0.67; Figure 3A) and considerably less on the BAG (median *r* = 0.39; Figure 3B). The latter finding indicates that the BAG is heavily model-dependent, and results from studies using different algorithms may not be directly comparable.

These findings are generally consistent with prior work. In adults, test-retest reliability of lifespan algorithms is high overall (Bacas et al., 2023), and the BAG is less reliable than predicted brain age (Dörfel et al., 2023). In youth, the closest comparison to our work is a recent systematic evaluation of five of these algorithms (Michael et al., 2026), which assessed accuracy and cross-algorithm agreement but not test-retest reliability. Consistent with their findings, algorithms agreed only moderately with one another on predicted brain age, and even less so on the BAG. The clearest difference from their findings concerns training age range. They found that the degree to which an algorithm’s training range overlapped the sample strongly predicted accuracy, with narrow (Whitmore) and predominantly adult (Kaufmann) ranges performing worst. In contrast, we found that most algorithms were reliable regardless of this overlap, with all but Kaufmann falling in the good range when pooled across sequences. Whitmore is the clearest illustration of why accuracy and reliability can diverge: its narrow training age range led to poor accuracy, but good reliability, because predictions that barely vary are consistent across scans even when inaccurate. Together, these findings underscore that reliability and accuracy do not need to coincide.

Altogether, these results add to ongoing work evaluating brain age algorithms as a developmental biomarker, but more fundamental questions about the nature of brain age in youth remain open. Unlike in adults, where an “older” brain is often interpreted as a signal of accelerated aging and greater health risk, developmental timing in youth is harder to interpret. Advanced brain maturation may be maladaptive (e.g., resulting in a shortened window of plasticity (Tottenham, 2020)), adaptive in some contexts (e.g., reducing anxiety following early adversity (Gee et al., 2013)), or simply represent normal variation. Similarly, variation in developmental trajectories has been attributed to a multitude of sources, from stress and adversity exposure (Drobinin et al., 2022) to protective factors such as supportive caregiving to genetics, or once again to normal individual variation.

One response to these concerns has been to reconsider the use of brain age itself as a biomarker. Recently, brain age has been reconceptualized as a first-generation measure, like early epigenetic clocks (Whitman et al., 2025). For those clocks, better predictions of chronological age did not result in better predictions of health outcomes (Schulz et al., 2025). Similarly, recent work suggests that the *rate* of aging may predict health outcomes better than age itself. For example, DunedinPACNI, a model trained on the rate of biological aging, relates to clinical outcomes as strongly as or more strongly than the BAG, with which it correlates only modestly (Whitman et al., 2025). An analogous developmental measure, trained on outcomes like early-life adversity or psychopathology, could likewise outperform the BAG.

Our study has several limitations. First, data are cross-sectional. Because repeated scans were conducted within a single session, we could only measure within-session reliability, which does not account for change over time or variation across scanners. Second, the Healthy Brain Network sample is clinically heterogeneous but not epidemiologically representative, and our subsample comprises only those with repeated scans, who may differ from the larger cohort.

We also did not examine moderators of reliability such as head motion, psychopathology, or demographic composition. Finally, we evaluated only structural T1-weighted MRI. Biological age can also be estimated from diffusion or functional imaging, so our conclusions apply only to brain age based on structural imaging.

The current study applied six brain age algorithms to assess the test-retest reliability of the brain age gap and predicted brain age in a heterogeneous pediatric sample from the Healthy Brain Network. Notably, we used repeat scans acquired within a single session under two acquisition protocols. We found that test-retest reliability for most algorithms was good for brain age but dropped to moderate for the BAG, indicating that roughly 30% to 45% of the variation in brain age gap may be related to measurement error. We also tested test-retest agreement using Bland-Altman analyses and found that the limits of agreement of the BAG were highly variable across algorithms and, for most algorithms, wide enough that one child’s BAG could differ by years between scans. Our results also confirmed that the BAG is limited by proportional bias (which was not consistently remedied by bias correction), model dependence, and acquisition sensitivity. Together, these results indicate that further work is needed to improve the reliability of the BAG and support its use as a stand-alone measure of brain development in youth.

## 5. ADDITIONAL INFORMATION

### 5.1 Declaration of the use of AI

Claude Opus 5.5 was used to assist in code development, clarify phrasing of statistical concepts, and proofread the manuscript.

### 5.2 Data and Code Availability

Data were obtained from the Healthy Brain Network (HBN; Alexander et al., 2017) through the 1,000 Functional Connectomes Project and International Neuroimaging Data-sharing Initiative (FCP/INDI), which openly shares imaging data with participant age and sex. Additional demographic data were accessed under the HBN Data Usage Agreement. Analysis code and all participant-level brain age estimates are archived. The brain age models used are described and cited in Section 2.3.

### 5.3 Author Contributions

Kristen A O’Connor: Data curation, Formal analysis, Investigation, Methodology, Project administration, Resources, Software, Validation, Visualization, Writing – Original Draft; Jamie L Hanson: Conceptualization, Data curation, Formal analysis, Funding acquisition, Investigation, Methodology, Project administration, Resources, Software, Supervision, Validation, Visualization, Writing – Review & Editing.

## Data Availability

All data produced in the present study are available upon reasonable request to the authors.

https://fcon_1000.projects.nitrc.org/indi/cmi_healthy_brain_network/Data.html

## 5.6 Acknowledgements

This research was supported in part by the University of Pittsburgh Center for Research Computing and Data, RRID:SCR_022735, through the resources provided. Specifically, this work used the HTC cluster, which is supported by NIH award number S10OD028483, and the H2P cluster, which is supported by NSF award number OAC-2117681.

## 5.7 Supplementary Material

**Table S1.**
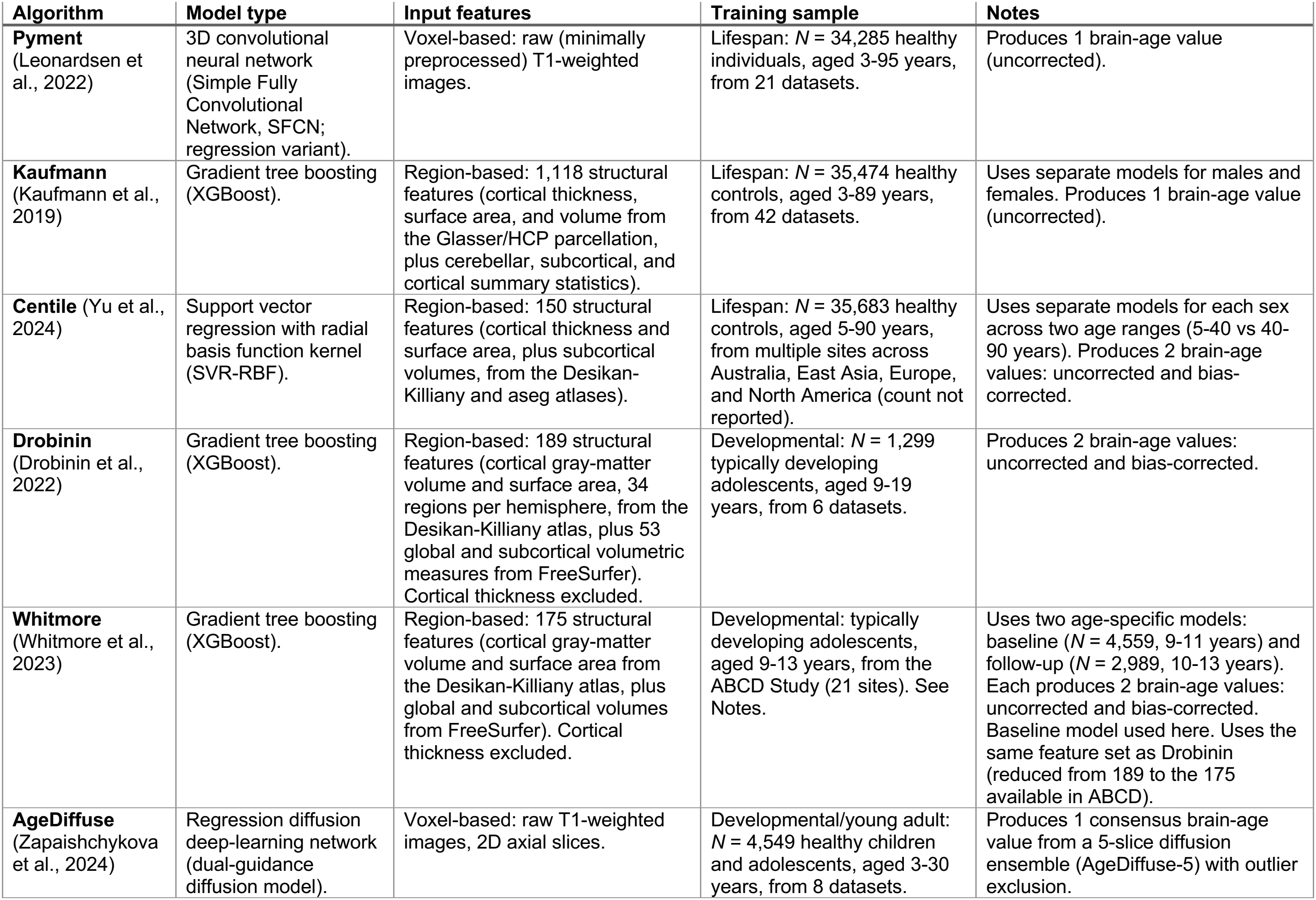
Overview of Brain Age Algorithms.

**Table S2.** Test-Retest Reliability of Predicted Brain Age.

| Algorithm | HCP | vNavNorm | Pooled |
|---|---|---|---|
| Centile | 0.81 [0.74, 0.87] | 0.91 [0.87, 0.93] | 0.86 [0.83, 0.89] |
| Centile (corrected) | 0.80 [0.73, 0.86] | 0.90 [0.86, 0.93] | 0.86 [0.82, 0.89] |
| AgeDiffuse | 0.83 [0.76, 0.88] | 0.87 [0.82, 0.91] | 0.85 [0.81, 0.88] |
| Pyment | 0.74 [0.65, 0.81] | 0.88 [0.83, 0.91] | 0.81 [0.76, 0.85] |
| Whitmore | 0.76 [0.67, 0.82] | 0.85 [0.79, 0.89] | 0.81 [0.76, 0.85] |
| Whitmore (corrected) | 0.76 [0.67, 0.82] | 0.85 [0.79, 0.89] | 0.81 [0.76, 0.85] |
| Drobinin (corrected) | 0.73 [0.62, 0.81] | 0.85 [0.79, 0.89] | 0.80 [0.73, 0.85] |
| Drobinin | 0.73 [0.62, 0.81] | 0.85 [0.79, 0.89] | 0.80 [0.73, 0.85] |
| Kaufmann | 0.49 [0.34, 0.61] | 0.74 [0.65, 0.81] | 0.61 [0.52, 0.68] |

*Note.* Rows are ordered by mean ICC across the HCP, vNavNorm, and pooled estimates, from highest to lowest. Values are ICC(2,1) [95% CI] between two within-session runs. Run pairs: 118 to 127 per sequence and 237 to 251 pooled. Pooled estimates combine each participant's HCP and vNavNorm run pairs. ICC = intraclass correlation coefficient; HCP = Human Connectome Project sequence; vNavNorm = volumetric navigator sequence.

**Table S3.** Test-Retest Reliability of the BAG.

| Algorithm | HCP | vNavNorm | Pooled |
|---|---|---|---|
| Whitmore | 0.999 [0.998, 0.999] | 0.999 [0.999, 0.999] | 0.999 [0.999, 0.999] |
| Whitmore (corrected) | 0.96 [0.94, 0.97] | 0.97 [0.96, 0.98] | 0.97 [0.96, 0.97] |
| Drobinin | 0.86 [0.79, 0.90] | 0.92 [0.88, 0.94] | 0.89 [0.85, 0.92] |
| Centile (corrected) | 0.69 [0.57, 0.77] | 0.75 [0.66, 0.82] | 0.71 [0.64, 0.77] |
| Drobinin (corrected) | 0.63 [0.49, 0.73] | 0.77 [0.68, 0.83] | 0.70 [0.62, 0.77] |
| AgeDiffuse | 0.64 [0.53, 0.74] | 0.75 [0.66, 0.82] | 0.70 [0.63, 0.76] |
| Centile | 0.66 [0.54, 0.75] | 0.73 [0.63, 0.80] | 0.69 [0.61, 0.75] |
| Pyment | 0.54 [0.39, 0.65] | 0.65 [0.54, 0.75] | 0.58 [0.49, 0.66] |
| Kaufmann | 0.48 [0.33, 0.61] | 0.67 [0.56, 0.76] | 0.56 [0.46, 0.64] |

*Note.* Rows are ordered by mean ICC across the HCP, vNavNorm, and pooled estimates, from highest to lowest. Values are ICC(2,1) [95% CI] between two within-session runs. Run pairs: 118 to 127 per sequence and 237 to 251 pooled. Pooled estimates combine each participant's HCP and vNavNorm run pairs. Whitmore values are shown to three decimals because they round to 1.00. ICC = intraclass correlation coefficient; HCP = Human Connectome Project sequence; vNavNorm = volumetric navigator sequence; BAG = brain age gap.

**Table S4.** Test-Retest Agreement of Predicted Brain Age (Bland-Altman)

|  |  |  |  | 95% LoA (years) |  |  |
| Sequence | Algorithm | Bias (years) | *SD* of difference (years) | Lower | Upper | *n* (pairs) |
|---|---|---|---|---|---|---|
| HCP | AgeDiffuse | -0.31 | 1.87 | -3.98 | 3.36 | 124 |
|  | Centile | 0.59 | 2.43 | -4.17 | 5.34 | 119 |
|  | Centile (corrected) | 0.59 | 2.43 | -4.17 | 5.34 | 119 |
|  | Drobinin | 0.47 | 1.43 | -2.34 | 3.27 | 119 |
|  | Drobinin (corrected) | 0.85 | 2.60 | -4.26 | 5.95 | 119 |
|  | Kaufmann | 1.99 | 8.47 | -14.60 | 18.59 | 119 |
|  | Pyment | 0.61 | 2.83 | -4.94 | 6.16 | 118 |
|  | Whitmore | 0.03 | 0.17 | -0.29 | 0.36 | 119 |
|  | Whitmore (corrected) | 0.17 | 0.82 | -1.45 | 1.78 | 119 |
| vNavNorm | AgeDiffuse | -0.24 | 1.60 | -3.38 | 2.90 | 127 |
|  | Centile | 0.12 | 1.94 | -3.69 | 3.93 | 121 |
|  | Centile (corrected) | 0.12 | 1.94 | -3.69 | 3.93 | 121 |
|  | Drobinin | 0.26 | 1.07 | -1.83 | 2.36 | 121 |
|  | Drobinin (corrected) | 0.48 | 1.94 | -3.33 | 4.29 | 121 |
|  | Kaufmann | 0.85 | 5.24 | -9.42 | 11.11 | 121 |
|  | Pyment | -0.10 | 1.92 | -3.87 | 3.67 | 119 |
|  | Whitmore | 0.01 | 0.14 | -0.26 | 0.28 | 121 |
|  | Whitmore (corrected) | 0.05 | 0.69 | -1.30 | 1.40 | 121 |
| Pooled | AgeDiffuse | -0.28 | 1.74 | -3.68 | 3.13 | 251 |
|  | Centile | 0.35 | 2.20 | -3.97 | 4.67 | 240 |
|  | Centile (corrected) | 0.35 | 2.20 | -3.97 | 4.67 | 240 |
|  | Drobinin | 0.36 | 1.26 | -2.11 | 2.84 | 240 |
|  | Drobinin (corrected) | 0.66 | 2.30 | -3.84 | 5.16 | 240 |
|  | Kaufmann | 1.42 | 7.03 | -12.37 | 15.20 | 240 |
|  | Pyment | 0.25 | 2.44 | -4.53 | 5.03 | 237 |
|  | Whitmore | 0.02 | 0.15 | -0.28 | 0.32 | 240 |
|  | Whitmore (corrected) | 0.11 | 0.76 | -1.38 | 1.59 | 240 |

*Note.* Values are shown separately for the HCP and vNavNorm sequences and pooled across sequences. Figure 2A shows the pooled values. Differences are run-02 minus run-01. LoA = limits of agreement (bias ± 1.96 SD); HCP = Human Connectome Project sequence; vNavNorm = volumetric navigator sequence.

**Table S5.** Test-Retest Agreement of the BAG (Bland-Altman)

|  |  |  |  | 95% LoA (years) |  |  |
| Sequence | Algorithm | Bias (years) | *SD* of difference (years) | Lower | Upper | *n* (pairs) |
|---|---|---|---|---|---|---|
| HCP | AgeDiffuse | -0.31 | 1.87 | -3.98 | 3.36 | 124 |
|  | Centile | 0.59 | 2.43 | -4.17 | 5.34 | 119 |
|  | Centile (corrected) | 0.59 | 2.43 | -4.17 | 5.34 | 119 |
|  | Drobinin | 0.47 | 1.43 | -2.34 | 3.27 | 119 |
|  | Drobinin (corrected) | 0.85 | 2.60 | -4.26 | 5.95 | 119 |
|  | Kaufmann | 1.99 | 8.47 | -14.60 | 18.59 | 119 |
|  | Pyment | 0.61 | 2.83 | -4.94 | 6.16 | 118 |
|  | Whitmore | 0.03 | 0.17 | -0.29 | 0.36 | 119 |
|  | Whitmore (corrected) | 0.17 | 0.82 | -1.45 | 1.78 | 119 |
| vNavNorm | AgeDiffuse | -0.24 | 1.60 | -3.38 | 2.90 | 127 |
|  | Centile | 0.12 | 1.94 | -3.69 | 3.93 | 121 |
|  | Centile (corrected) | 0.12 | 1.94 | -3.69 | 3.93 | 121 |
|  | Drobinin | 0.26 | 1.07 | -1.83 | 2.36 | 121 |
|  | Drobinin (corrected) | 0.48 | 1.94 | -3.33 | 4.29 | 121 |
|  | Kaufmann | 0.85 | 5.24 | -9.42 | 11.11 | 121 |
|  | Pyment | -0.10 | 1.92 | -3.87 | 3.67 | 119 |
|  | Whitmore | 0.01 | 0.14 | -0.26 | 0.28 | 121 |
|  | Whitmore (corrected) | 0.05 | 0.69 | -1.30 | 1.40 | 121 |
| Pooled | AgeDiffuse | -0.28 | 1.74 | -3.68 | 3.13 | 251 |
|  | Centile | 0.35 | 2.20 | -3.97 | 4.67 | 240 |
|  | Centile (corrected) | 0.35 | 2.20 | -3.97 | 4.67 | 240 |
|  | Drobinin | 0.36 | 1.26 | -2.11 | 2.84 | 240 |
|  | Drobinin (corrected) | 0.66 | 2.30 | -3.84 | 5.16 | 240 |
|  | Kaufmann | 1.42 | 7.03 | -12.37 | 15.20 | 240 |
|  | Pyment | 0.25 | 2.44 | -4.53 | 5.03 | 237 |
|  | Whitmore | 0.02 | 0.15 | -0.28 | 0.32 | 240 |
|  | Whitmore (corrected) | 0.11 | 0.76 | -1.38 | 1.59 | 240 |

*Note.* Values are shown separately for the HCP and vNavNorm sequences and pooled across sequences. Figure 2B shows the pooled values. Differences are run-02 minus run-01. LoA = limits of agreement (bias ± 1.96 SD); HCP = Human Connectome Project sequence; vNavNorm = volumetric navigator sequence; BAG = brain age gap.

**Table S6.** Agreement of the BAG With Chronological Age (Bland-Altman)

| Algorithm | Mean BAG (years) | *SD* (years) | 95% LoA (years) |  | *n* (scans) |
|  |  |  | Lower | Upper |  |
|---|---|---|---|---|---|
| AgeDiffuse | -0.50 | 2.26 | -4.93 | 3.92 | 505 |
| Centile | 2.16 | 2.85 | -3.42 | 7.74 | 493 |
| Centile (corrected) | 1.32 | 2.96 | -4.48 | 7.13 | 493 |
| Drobinin | 1.76 | 2.78 | -3.68 | 7.20 | 493 |
| Drobinin (corrected) | 0.83 | 3.11 | -5.26 | 6.92 | 493 |
| Kaufmann | 6.38 | 7.87 | -9.04 | 21.80 | 493 |
| Pyment | 1.19 | 2.89 | -4.48 | 6.86 | 489 |
| Whitmore | -1.32 | 3.44 | -8.07 | 5.43 | 493 |
| Whitmore (corrected) | -0.86 | 2.97 | -6.68 | 4.95 | 493 |

*Note.* BAG = brain age gap; LoA = limits of agreement (mean ± 1.96 *SD*).

**Table S7.** Age-Related (Proportional) Bias of the BAG.

| Algorithm | Slope | Intercept (years) | *n* (scans) |
|---|---|---|---|
| AgeDiffuse | -0.30 | 2.89 | 505 |
| Centile | -0.12 | 3.57 | 493 |
| Centile (corrected) | -0.17 | 3.31 | 493 |
| Drobinin | -0.64 | 8.98 | 493 |
| Drobinin (corrected) | -0.34 | 4.67 | 493 |
| Kaufmann | -0.29 | 9.67 | 493 |
| Pyment | -0.20 | 3.41 | 489 |
| Whitmore | -0.96 | 9.54 | 493 |
| Whitmore (corrected) | -0.78 | 8.03 | 493 |

*Note.* BAG = brain age gap. Slope and intercept are from the linear regression of the BAG on chronological age.

**Table S8.** Agreement Among Predicted Brain Ages.

| Variable | 1 | 2 | 3 | 4 | 5 | 6 | 7 | 8 | 9 |
|---|---|---|---|---|---|---|---|---|---|
| 1. Chronological age |  |  |  |  |  |  |  |  |  |
| 2. Kaufmann | 0.35 |  |  |  |  |  |  |  |  |
| 3. Whitmore | 0.65 | 0.53 |  |  |  |  |  |  |  |
| 4. Whitmore (corrected) | 0.65 | 0.53 | 1.00 |  |  |  |  |  |  |
| 5. Drobinin | 0.66 | 0.67 | 0.83 | 0.83 |  |  |  |  |  |
| 6. Drobinin (corrected) | 0.66 | 0.67 | 0.83 | 0.83 | 1.00 |  |  |  |  |
| 7. AgeDiffuse | 0.79 | 0.27 | 0.61 | 0.61 | 0.59 | 0.59 |  |  |  |
| 8. Pyment | 0.73 | 0.51 | 0.70 | 0.70 | 0.76 | 0.76 | 0.69 |  |  |
| 9. Centile | 0.76 | 0.46 | 0.64 | 0.64 | 0.74 | 0.74 | 0.66 | 0.72 |  |
| 10. Centile (corrected) | 0.73 | 0.47 | 0.62 | 0.62 | 0.73 | 0.73 | 0.65 | 0.71 | 1.00 |

*Note.* Variables are ordered by hierarchical clustering, with chronological age listed first. Pearson correlations; listwise deletion, *n* = 483 scans.

**Table S9.**
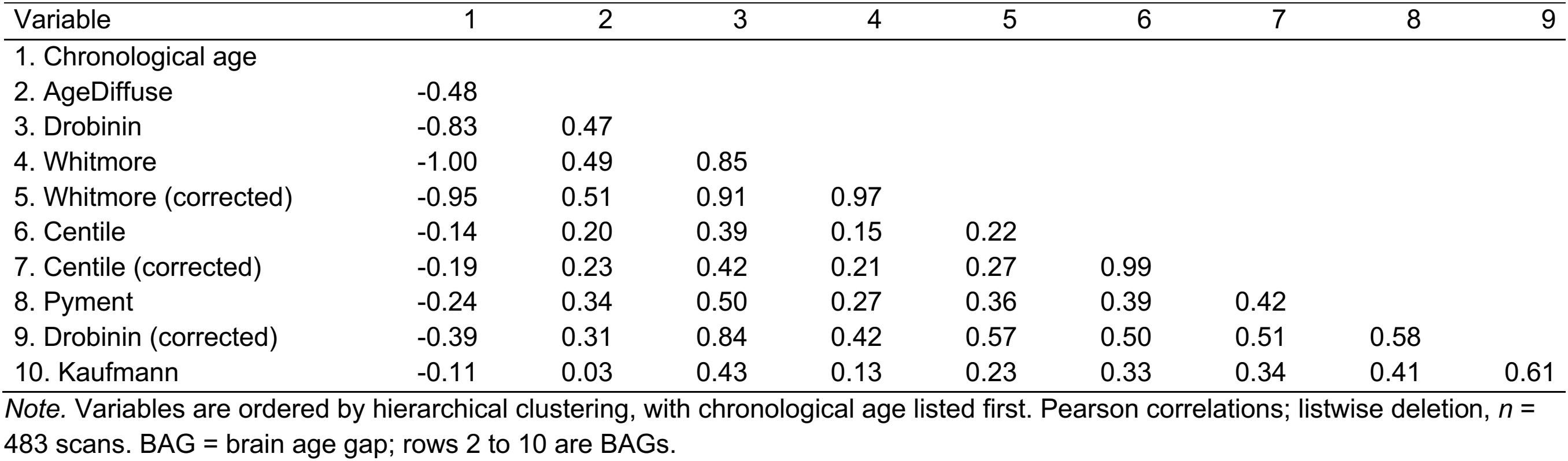
Agreement Among BAGs.

